# Saturated and Polyunsaturated Fatty-Acid Dysregulation in Adolescent Major Depressive Disorder: A Systems-Biology Investigation

**DOI:** 10.64898/2026.12.10.26370177

**Authors:** Ping Wang, Abbas F. Almulla, Zichen Xiong, Yaoyin Zhang, Juan Li, Tangcong Chen, Yueyang Luo, Yulan Huang, Yingqian Zhang, Michael Maes

## Abstract

Circulating fatty acids (FAs) have been implicated in major depressive disorder (MDD), but little is known about their associations with different clinical dimensions of adolescent MDD. This cross-sectional study included 132 adolescents aged 12–18 years (79 with MDD and 53 healthy controls). Serum free FAs were analyzed individually and grouped into modules based on chain length, saturation, and omega family. Primary analyses examined associations of FA modules and adverse childhood experiences with six clinical and psychological dimensions using multiple regression with cross-validation. C16–C18 even-chain saturated fatty acids (SFAs) were positively associated with affective symptoms (β = 0.474), somatic symptoms (β = 0.633), and suicidal ideation (β = 0.442). C20–C26 even-chain SFAs were positively associated with self-injurious behaviors (β = 0.499) and inversely with psychological resilience (β = −0.387). The polyunsaturated fatty acid (PUFA) core showed opposite associations with these two dimensions. Models incorporating FAs and adverse childhood experiences yielded cross-validated R² values of 0.623, 0.656, 0.544, 0.457, and 0.497 for these five dimensions, respectively. No FA construct was retained for self-regulation difficulties. Secondary analyses revealed increased C16:0, C18:0, selected longer-chain SFAs, and eicosapentaenoic acid (EPA), alongside decreased C14:0 and docosahexaenoic acid (DHA) concentrations and lower arachidonic acid/EPA and DHA/EPA ratios in MDD. Adolescent MDD is characterized by increased levels of selected SFAs and reduced long-chain n-6 PUFAs, suggesting disturbed FA homeostasis and lipid remodeling. These alterations, together with adverse childhood experiences, accounted for substantial proportions of variance in the depressive phenome, self-injurious behaviors, and psychological resilience.

**Highlight:**

- C16–C18 SFAs are linked to affective and somatic symptoms and suicidal ideation.
- C20–C26 SFAs are positively linked to NSSI and inversely linked to resilience.
- Fatty acids and childhood adversity jointly relate to distinct clinical dimensions.
- Adolescent MDD shows a shift towards increased FA saturation.
- Serum EPA is increased and DHA decreased in adolescent MDD.

## 1. Introduction

Major depressive disorder (MDD) represents a substantial global public health burden. Among adolescents and young adults, the absolute numbers of prevalent and incident cases and disability-adjusted life years (DALYs) attributable to MDD have increased substantially over recent decades (Zhang et al., 2025). Adolescence is a critical developmental period during which MDD may disrupt neurodevelopment, psychosocial functioning, and educational attainment, with adverse consequences extending into adulthood (Avenevoli et al., 2015; Weavers et al., 2021). Despite increasing research into the pathophysiology of depression, the biological pathways underpinning adolescent MDD and its diverse clinical manifestations remain incompletely understood.

The pathophysiology of MDD involves complex interactions among neuroimmune, metabolic, and oxidative stress pathways, as conceptualized within the neuroimmune–metabolic–oxidative stress (NIMETOX) framework (Maes et al., 2025a). Fatty acids (FAs) are integral to these pathways through their roles in cellular bioenergetics, membrane architecture and fluidity, mitochondrial and peroxisomal metabolism, immune regulation, and lipid-mediated signaling (Morris et al., 2026).

Early studies of FA abnormalities in adults with MDD focused primarily on omega-3 and omega-6 polyunsaturated fatty acids (PUFAs), particularly eicosapentaenoic acid (EPA), docosahexaenoic acid (DHA), arachidonic acid (AA), and their relative proportions. Maes et al. (1996, 1999) were the first to report reduced EPA and total omega-3 PUFA levels in serum lipid fractions (phospholipids and cholesteryl esters) of adult patients with MDD, accompanied by increased AA/EPA and omega-6/omega-3 ratios. Peet et al. (1998) subsequently reported reduced total omega-3 PUFAs and DHA in erythrocyte membrane phospholipids of patients with depression. Subsequent investigations extended these findings to broader alterations in FA composition. Assies et al. (2010) reported abnormalities in saturated fatty acids (SFAs), monounsaturated fatty acids (MUFAs), and PUFAs in adults with recurrent MDD, with the direction of these alterations depending on carbon-chain length. Most SFA and MUFA species with chain lengths of C18 or less were increased, whereas most species with chain lengths exceeding C20 were decreased. These findings suggest that FA abnormalities in MDD extend beyond omega-3 PUFA deficiencies and may involve more extensive disturbances in FA homeostasis, including chain elongation, desaturation, and degradation (Maes et al., 2026).

Studies in children and adolescents with depression have also identified alterations in peripheral FA composition. Pottala et al. (2012) and others (McNamara et al., 2014; Osuna et al., 2023) reported abnormalities in erythrocyte FA profiles, including reduced omega-3 PUFA status. Using plasma metabolomic profiling, Zhou et al. (2019) identified alterations in several SFAs and MUFAs, as well as EPA and AA, in children and adolescents with MDD. More recently, Wang et al. (2025) extended these investigations to the erythrocyte membrane lipidome, reporting reduced PUFAs, increased SFAs and MUFAs, and elevated levels of oxidized lipids in adolescents and young adults with depression. Collectively, these findings indicate that FA abnormalities in younger populations extend beyond conventional omega-3 PUFA measures and involve multiple FA classes and lipid compartments. Nevertheless, the extent to which these abnormalities reflect coordinated alterations in structurally and functionally related FA species, rather than changes in individual FAs, remains insufficiently explored. MDD is a diagnostically heterogeneous condition encompassing diverse clinical manifestations that cannot be adequately captured by diagnostic status or overall depression severity alone (Fried and Nesse, 2015; Lynall and McIntosh, 2023). Previous studies have linked peripheral FA profiles to specific psychopathological, cognitive, and behavioral characteristics. In adults with depression, Sublette et al. (2006) reported that lower DHA proportions and higher omega-6/omega-3 ratios in plasma phospholipids predicted subsequent suicide attempts. Studies in children and adolescents with attention-deficit/hyperactivity disorder (ADHD) have reported reduced circulating omega-3 PUFA levels, particularly DHA (Chang et al., 2018; Hawkey and Nigg, 2014). D’Helft et al. (2022) reviewed the potential therapeutic relevance of the omega-6 PUFA gamma-linolenic acid (GLA) in combination with omega-3 PUFA supplementation in ADHD. In schoolchildren, Montgomery et al. (2013) found that lower circulating long-chain omega-3 PUFA levels were associated with poorer cognitive and behavioral performance. Wang et al. (2025) further showed that erythrocyte membrane lipid species were differentially associated with depressive symptoms and cognitive functioning in adolescents and young adults with depression.

Our recent findings further support the multidimensional nature of adolescent MDD, with affective distress, suicidal ideation, non-suicidal self-injury (NSSI), and self-regulation difficulties representing related but distinguishable domains that share several psychosocial and cognitive-emotional correlates. Adverse childhood experiences, including childhood maltreatment, bullying victimization, family dysfunction, and maladaptive parenting, have been associated with these clinical manifestations (Li et al., 2024), while childhood adversity has also been associated with lower psychological resilience (Wang et al., 2026; Watters et al., 2023). Emerging evidence suggests that psychosocial adversity is also associated with alterations in lipid and FA metabolism. In adolescents with MDD, Chen et al. (2024) identified associations between childhood maltreatment and selected plasma metabolites, including FAs and acylcarnitines. Associations between lipid species and psychological characteristics, including childhood maltreatment and coping strategies, have also been reported in adolescent MDD (Wang et al., 2025). These findings raise the possibility that adverse childhood experiences and disturbances in FA homeostasis are interrelated and may jointly contribute to the clinical heterogeneity of adolescent MDD. However, few studies have examined their independent and combined associations with distinct psychopathological and psychological dimensions within a common analytical framework. Together, these observations underscore the importance of examining the associations between FA profiles and specific clinical dimensions rather than relying exclusively on categorical MDD diagnoses or overall depression severity scores.

Hence, the primary aim of the present study was to examine the associations of serum FA profiles and adverse childhood experiences with six clinical and psychological dimensions. Rather than focusing exclusively on individual FAs, we constructed FA modules based on structural and biochemical characteristics, including carbon-chain length, degree of saturation, and omega family. We hypothesized that (a) alterations in these FA modules would be differentially associated with the six clinical and psychological dimensions and (b) FA abnormalities would explain significant proportions of the variance in these dimensions above and beyond the associations with adverse childhood experiences. The secondary aim was to examine differences in individual FAs and FA modules between adolescents with MDD and healthy controls (HCs), thereby identifying the FA profiles associated with adolescent MDD.

## 2. Methods

### 2.1 Participants

This cross-sectional case–control study included adolescents with MDD and HCs recruited between December 2024 and January 2026. Patients with MDD were recruited from the inpatient unit of the Sichuan Provincial Center for Mental Health and were diagnosed by experienced psychiatrists according to Diagnostic and Statistical Manual of Mental Disorders, Fifth Edition (DSM-5) criteria. Eligible patients were aged 12–18 years and had a 24-item Hamilton Depression Rating Scale (HAMD-24) score > 17 at admission. Exclusion criteria for patients and controls included neurological disorders, significant head trauma, or medical conditions (e.g., diabetes mellitus or active infectious diseases); psychiatric disorders, including bipolar disorder, schizophrenia spectrum disorders, autism spectrum disorder, intellectual disability, conduct disorder, obsessive-compulsive disorder, or other pervasive developmental disorders; and a history of psychoactive substance abuse, except nicotine dependence. Controls were recruited from the community and via social media, with group matching for age and sex. Controls were excluded if they had any current or lifetime DSM-5 diagnosis of MDD. A total of 133 participants were enrolled (80 MDD and 53 HCs). One participant with MDD was excluded from the fatty-acid analyses because marked lipemia precluded valid FA measurement, yielding a final analytical sample of 132 participants (79 MDD and 53 HCs).

The study was approved by the Ethics Committee of the University of Electronic Science and Technology of China (Approval No. 31682) and conducted in accordance with the Declaration of Helsinki. Written informed consent was obtained from participants aged 18 years; for minors, written informed consent was obtained from a parent or legal guardian together with written adolescent assent.

### 2.2 Clinical and Psychosocial Measures and Derived Dimensions

Demographic and clinical information was obtained from medical records and verified through semi-structured clinical interviews. Depressive and anxiety symptom severity was assessed using the validated Chinese versions of the 24-item Hamilton Depression Rating Scale (HAMD-24) and the 14-item Hamilton Anxiety Rating Scale (HAMA-14), respectively.

All participants underwent a standardized clinical and psychological assessment using established clinician-administered and self-report instruments. Patients with MDD were assessed within 24 hours of admission, before inpatient treatment was initiated, whereas healthy controls completed the assessments on the day of enrollment. Six outcome dimensions were examined in the FA–clinical analyses: affective distress, somatic symptoms, suicidal ideation, NSSI spectrum, self-regulation difficulties, and resilience. Affective distress was represented by a previously derived first-component score based on the Children’s Depression Inventory (CDI) and Screen for Child Anxiety Related Emotional Disorders (SCARED). Suicidal ideation was represented by a first-component score derived from the Beck Scale for Suicide Ideation (BSSI) (Beck et al., 1979) and Columbia–Suicide Severity Rating Scale (C-SSRS) (Posner et al., 2011) indicators. NSSI spectrum was summarized from behavioral indicators of the Ottawa Self-Injury Inventory (OSI) (Nixon et al., 2015), self-regulation difficulties from Swanson, Nolan, and Pelham Rating Scale (SNAP-IV) (Swanson, 1992) dimensions, and resilience from Connor–Davidson Resilience Scale (CD-RISC) (Connor and Davidson, 2003) dimensions. Somatic symptoms were indexed by the Patient Health Questionnaire-15 (PHQ-15) (Zhang et al., 2016) total score.

Psychological stressors comprised childhood trauma, bullying, family dysfunction, and maladaptive parenting, assessed using the Childhood Trauma Questionnaire–Short Form (CTQ-SF) (Bernstein et al., 2003), Delaware Bullying Victimization Scale (Xie et al., 2015), Family Assessment Device (FAD) (Epstein et al., 1983), and Parent–Child Relationship Diagnostic Test (PCRT) (Zhou and Fang, 1993), respectively.

Exact indicator composition is provided in Supplementary Tables S1 and S2.

### 2.3 Blood Sampling and Fatty-Acid Measurement

Fasting venous blood samples were collected between 06:30 and 08:00 h. Serum was separated by centrifugation and stored at −80,^∘^ C until analysis.

Serum free fatty acids were quantified by targeted ultra-performance liquid chromatography–tandem mass spectrometry (UPLC–MS/MS) at Guangzhou Verygenome Technology Co., Ltd. (Guangzhou, China). Fatty acids were extracted from serum using a methanol/methyl tert-butyl ether (MTBE)-based procedure and analyzed on an ACQUITY UPLC system coupled to an AB SCIEX Triple Quad 6500+ mass spectrometer using electrospray ionization and multiple-reaction monitoring. Pooled quality-control (QC) samples prepared from study samples were included to assess analytical reproducibility. Fatty-acid concentrations were reported in *μ*g/mL. Additional analytical details are provided in the Supplementary Methods.

### 2.4 Fatty-Acid Data Processing and Construction of Composite Scores

Fatty acids with a quality-control relative standard deviation (QC-RSD) ≥ 30% or insufficient structural resolution to distinguish potentially overlapping isomeric species were excluded from downstream analyses. After quality-control and structural-identification filtering, 54 individual FAs were retained. Concentrations of all retained FAs were natural-log transformed before individual-FA, multivariate, construct-level, and clinical analyses.

Eight composite FA constructs and two ratio indicators were included in the final analytical framework. The composite constructs comprised medium-chain fatty acids (MCFA), C16–C18 even-chain SFAs, C20–C26 even-chain SFAs, C15–C17 odd-chain SFAs, C19–C25 odd-chain SFAs, long-chain (LC) n-3 PUFA, LC n-6 PUFA, and a PUFA core. The ratio indicators were AA/EPA and DHA/EPA.

Initial FA groupings were defined according to chain length, saturation, and omega-family classification. During exploratory evaluation of construct composition, broader even- and odd-chain SFA groupings showed marked directional heterogeneity among their constituent FAs. The final SFA architecture therefore retained separate C16–C18 and C20–C26 even-chain constructs and separate C15–C17 and C19–C25 odd-chain constructs. C14:0, which showed a pattern distinct from C16:0 and C18:0, was retained in species-level analyses but was not included in the final even-chain SFA composites. Once this construct architecture was established, it was held fixed for subsequent construct-level comparisons, clinical-association models, and robustness analyses.

For each composite construct, constituent log-transformed FA concentrations were standardized across the combined analytical sample and averaged with equal weighting. Ratio indicators were calculated from the corresponding log-transformed FA concentrations. Exact FA membership and ratio definitions are provided in Supplementary Table S4.

Fatty-acid names and shorthand annotations were standardized from laboratory-reported information using Liebisch et al. (2020), with omega-family suffixes retained where available (Supplementary Table S3). The LC n-3 and LC n-6 constructs comprised selected conventional long-chain n-3 and n-6 species, respectively, whereas the PUFA core comprised additional polyunsaturated species not included in these conventional long-chain constructs.

### 2.5 Statistical Analyses

Conventional diagnostic criteria for MDD and HC status were employed as sampling criteria to capture a broad spectrum of clinical severity, ranging from normal functioning to severe depressive symptomatology. The primary analytical strategy adopted a dimensional systems-biology approach, modelling the six continuous phenome scores as dependent variables. Categorical comparisons were conducted as secondary analyses to aid clinical interpretation and contextualize the findings within the existing literature.

Continuous variables were summarized as mean ± standard deviation (SD), and categorical variables as frequencies and percentages [n (%)]. Between-group comparisons were performed using Welch’s t-test, the Mann–Whitney U test, or Pearson’s chi-square test, as appropriate.

Within the MDD group, associations between medication exposure and the joint profile of ten FA indicators were examined using separate multivariate general linear models (GLMs) for each medication class (selective serotonin reuptake inhibitors (SSRIs), atypical antipsychotics, benzodiazepines, and mood stabilizers), adjusting for age, sex, and body mass index (BMI). Each medication class was coded as a binary variable (exposed versus unexposed). Pillai’s trace, F statistics, and p-values were reported.

Differences in the 54 QC-qualified individual FAs between adolescents with MDD and HCs were examined using analysis of covariance (ANCOVA), with diagnosis and sex as fixed factors and age and BMI as covariates.

Prior to modeling, the FA predictors were log-transformed, winsorized, and autoscaled. PCA was employed for dimensionality reduction and to identify biologically interpretable components capturing shared variance among FA measures. Partial least squares discriminant analysis (PLS-DA) was used to evaluate discrimination between adolescents with MDD and HCs using the QC-qualified FAs. Model performance was evaluated using repeated nested cross-validation (five outer folds, five inner folds, and 10 repetitions) and summarized by the area under the receiver operating characteristic curve (AUROC), accuracy, balanced accuracy, sensitivity, specificity, and F1-score. Permutation testing was performed using 500 randomly reassigned diagnostic labels.

Differences in the joint profile of eight FA composites and two PUFA ratios were examined using multivariate analysis of covariance (MANCOVA), with the same factors and covariates. Pillai’s trace was used to assess the overall effect of diagnosis, followed by univariate GLM ANCOVAs for the FA indicators.

Conventional univariate GLM analyses (ANCOVA) were performed for each FA measure. When heteroskedasticity was detected, sensitivity analyses using HC3 heteroskedasticity-consistent standard errors were conducted to assess the robustness of the results. The Benjamini–Hochberg false discovery rate (FDR) procedure was applied separately across the 54 individual FAs and the 10 composite and ratio indicators.

Random forest regression was used to assess the predictive performance of individual FA profiles for the six clinical dimensions in the pooled HC–MDD sample. Separate models were fitted for each outcome. Performance was evaluated using five-fold cross-validation repeated 1,000 times, reporting mean cross-validated (CV) R², CV root mean squared error (RMSE), and CV mean absolute error (MAE). Permutation testing was performed using 500 randomly permuted outcomes.

Associations of the eight FA composites and two PUFA ratios with the six clinical and four psychosocial dimensions were examined using partial Pearson correlations adjusted for age, sex, and BMI. Nominal two-sided p-values were reported without multiple-testing correction.

Multiple linear regression was used to examine the associations of FA and psychosocial stressors with the six clinical dimensions. Candidate predictors comprised eight FA composites, two PUFA ratios, and four psychosocial variables: childhood trauma, bullying, family dysfunction, and maladaptive parenting. Best-subset regression was performed for each outcome to identify parsimonious explanatory models. Model selection was based on the Bayesian information criterion (BIC), with a variance inflation factor (VIF) threshold of 2.5 to minimize multicollinearity. The resulting models were evaluated for their biological and clinical plausibility. Regression diagnostics included examination of residual distributions, heteroskedasticity, and influential observations using Cook’s distance. Model statistics included R², adjusted R², the overall F-test, standardized regression coefficients (β), t-statistics, and associated p-values. Given the explanatory nature of these analyses, emphasis was placed on the proportion of variance explained, the magnitude and direction of the associations, and their biological and clinical relevance. Five repetitions of five-fold cross-validation were performed, with predictor selection repeated within each training fold. Cross-validated R², RMSE, and MAE were calculated. Sensitivity analyses were performed by additionally adjusting the final regression models for BMI alone and for age, sex, and BMI jointly, while retaining the original predictors. EPA, DHA, AA, and the two PUFA ratios were also examined individually in relation to the six clinical dimensions using separate linear regression models adjusted for the same covariates, with FDR correction applied across the 30 comparisons. Statistical analyses were performed using IBM SPSS Statistics (version 31.0.0.0), Python (version 3.14.5), and R (version 4.4.2).

## 3. Results

### 3.1 Sample Characteristics

The final fatty-acid analytical sample comprised 132 adolescents, including 79 with MDD and 53 HCs. The groups did not differ significantly in age, sex, or BMI. Compared with HCs, adolescents with MDD had higher scores for affective distress, somatic symptoms, suicidal ideation, NSSI spectrum, and self-regulation difficulties, but lower resilience scores. The MDD group also had higher scores for childhood trauma, bullying victimization, family dysfunction, and maladaptive parenting (Table 1).

**Table 1.** Demographic, clinical, and psychosocial characteristics of the fatty-acid analytical sample.

| **Characteristic** | **HCs (*n* = 53)** | **MDD (*n* = 79)** | ***p* value** |
|---|---|---|---|
| Age, years | 15.13 ± 1.98 | 15.18 ± 1.95 | .898 |
| Female sex, *n* (%) | 29 (54.7) | 52 (65.8) | .199 |
| BMI, kg/m<sup>2</sup> | 19.90 ± 2.78 | 20.25 ± 3.59 | .902 |
| Affective distress | -1.01 ± 0.48 | 0.69 ± 0.60 | < .001 |
| Somatic symptoms | 1.25 ± 1.56 | 16.05 ± 5.59 | < .001 |
| Suicidal ideation | -0.93 ± 0.56 | 0.63 ± 0.70 | < .001 |
| NSSI spectrum | -0.83 ± 0.00 | 0.57 ± 0.95 | < .001 |
| Self-regulation difficulties | -0.66 ± 0.70 | 0.45 ± 0.92 | < .001 |
| Resilience | 0.87 ± 0.76 | -0.58 ± 0.67 | < .001 |
| Childhood trauma | -0.66 ± 0.63 | 0.45 ± 0.95 | < .001 |
| Bullying | -0.49 ± 0.39 | 0.34 ± 1.14 | < .001 |
| Family dysfunction | -0.57 ± 1.00 | 0.41 ± 0.78 | < .001 |
| Maladaptive parenting | -0.36 ± 0.86 | 0.26 ± 1.02 | < .001 |

*Note.* Values are mean ± SD or n (%), using available cases. Welch’s t-test was used for continuous variables, except BMI, somatic symptoms, NSSI and bullying (Mann–Whitney U test); sex was compared by Pearson’s χ<sup>2</sup> test. Clinical and psychosocial scores are first-component scores, except somatic symptoms (PHQ-15 total); NSSI had no variation in HCs. BMI, body mass index; HCs, healthy controls; MDD, major depressive disorder; NSSI, non-suicidal self-injury; PHQ-15, Patient Health Questionnaire-15; SD, standard deviation.

Among adolescents with MDD, recorded medication exposure included SSRIs in 34 (43.0%), atypical antipsychotics in 25 (31.6%), benzodiazepines in 38 (48.1%), and mood stabilizers in 10 (12.7%) patients. Within the MDD group, separate multivariate GLM analyses did not detect statistically significant associations between the overall FA profile and exposure to SSRIs (Pillai’s trace = 0.171, F(10, 65) = 1.343, p = 0.227), atypical antipsychotics (0.142, F(10, 65) = 1.077, p = 0.393), benzodiazepines (0.098, F(10, 65) = 0.709, p = 0.712), or mood stabilizers (0.133, F(10, 65) = 0.996, p = 0.457).

### 3.2 Individual Fatty-Acid Differences and Multivariate Profiles in Adolescent MDD

Following analytical quality-control and structural-identification filtering, 54 individual FAs were retained for analysis. Thirty of the 54 individual FAs differed significantly between groups after FDR correction.

Group differences varied across FA classes and chain lengths, with lower C14:0 but higher C16:0 and C18:0 in MDD, together with differences in several longer-chain saturated and unsaturated species. Among conventional PUFAs, EPA concentrations were higher and DHA concentrations lower in adolescents with MDD, whereas AA did not differ significantly between groups (Supplementary Table S3).

The PCA score plot showed partial separation between adolescents with MDD and HCs, with considerable overlap between the two groups. The first two principal components (PC1 and PC2) explained 21.9% and 16.2% of the total variance, respectively, accounting jointly for 38.1% of the variance in FA profiles. HCs tended to cluster towards positive PC1 and PC2 scores, whereas adolescents with MDD were predominantly distributed towards negative scores. The MDD group also exhibited greater dispersion along PC2 (Figure 1A).

**Figure 1.**
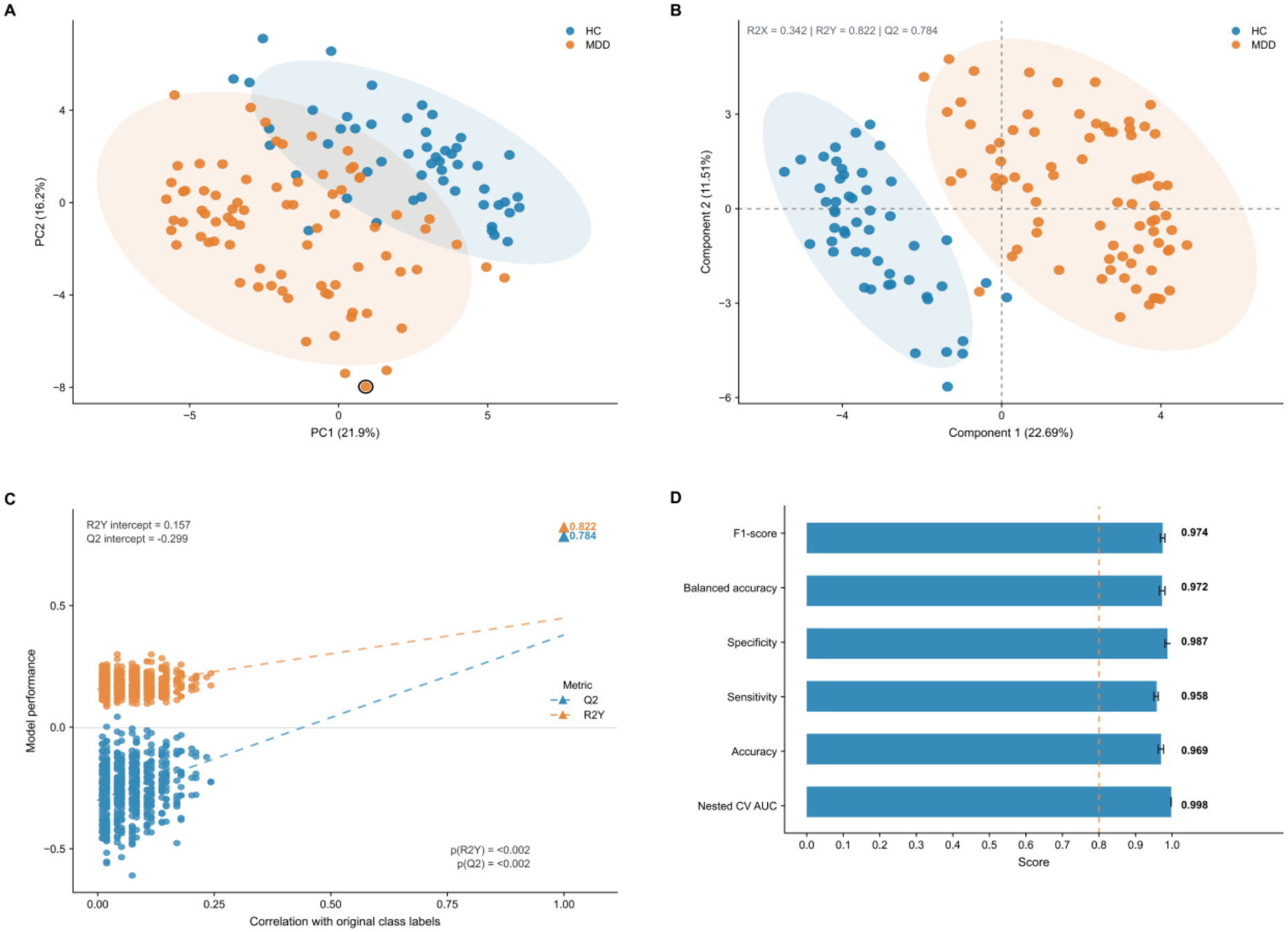
Multivariate fatty-acid profiles and diagnostic-group discrimination. (A) Principal component analysis (PCA) and (B) partial least squares discriminant analysis (PLS-DA) score plots for 54 fatty acids; ellipses represent 95% data regions. (C) Observed R²Y and Q² against 500 label permutations. (D) Classification performance from repeated nested cross-validation. HC, healthy control; MDD, major depressive disorder; AUC, area under the receiver operating characteristic curve.

PLS-DA revealed substantially clearer separation between the groups, with R²X = 0.342, R²Y = 0.822, and Q² = 0.784 (Figure 1B). Permutation testing confirmed the statistical significance of the model, with p < 0.002 for both R²Y and Q² (Figure 1C). Nested cross-validation demonstrated adequate discriminatory performance, yielding an AUROC of 0.998, a balanced accuracy of 0.972, and an F1-score of 0.974 (Figure 1D).

### 3.3 Group Differences in Fatty-Acid Constructs

The joint profile of eight FA composites and two PUFA ratios differed significantly between adolescents with MDD and HCs after adjustment for age, sex, and BMI (Pillai’s trace = 0.804, F(10, 118) = 48.24, *p* < 0.001). The largest standardized group differences were observed among SFA constructs and varied across chain-length groups. C16–C18 and C20–C26 even-chain SFAs were higher in MDD (β = 0.754 and 0.685, respectively; both *q* < 0.001). Among odd-chain SFAs, C19–C25 SFAs were higher in MDD (β = 0.475, *q* < 0.001), whereas C15–C17 SFAs did not differ significantly after FDR correction (Figure 2; Supplementary Table S5). In contrast, MCFA (β = −0.280, q = 0.003) and LC n-6 PUFA (β = −0.202, q = 0.029) composites were lower in MDD, whereas LC n-3 PUFA and the PUFA core did not differ significantly between groups. Both PUFA ratios were lower in MDD, with a larger standardized group difference for DHA/EPA (β = −0.397, q < 0.001) than for AA/EPA (β = −0.245, q = 0.008; Supplementary Table S5).

**Figure 2.**
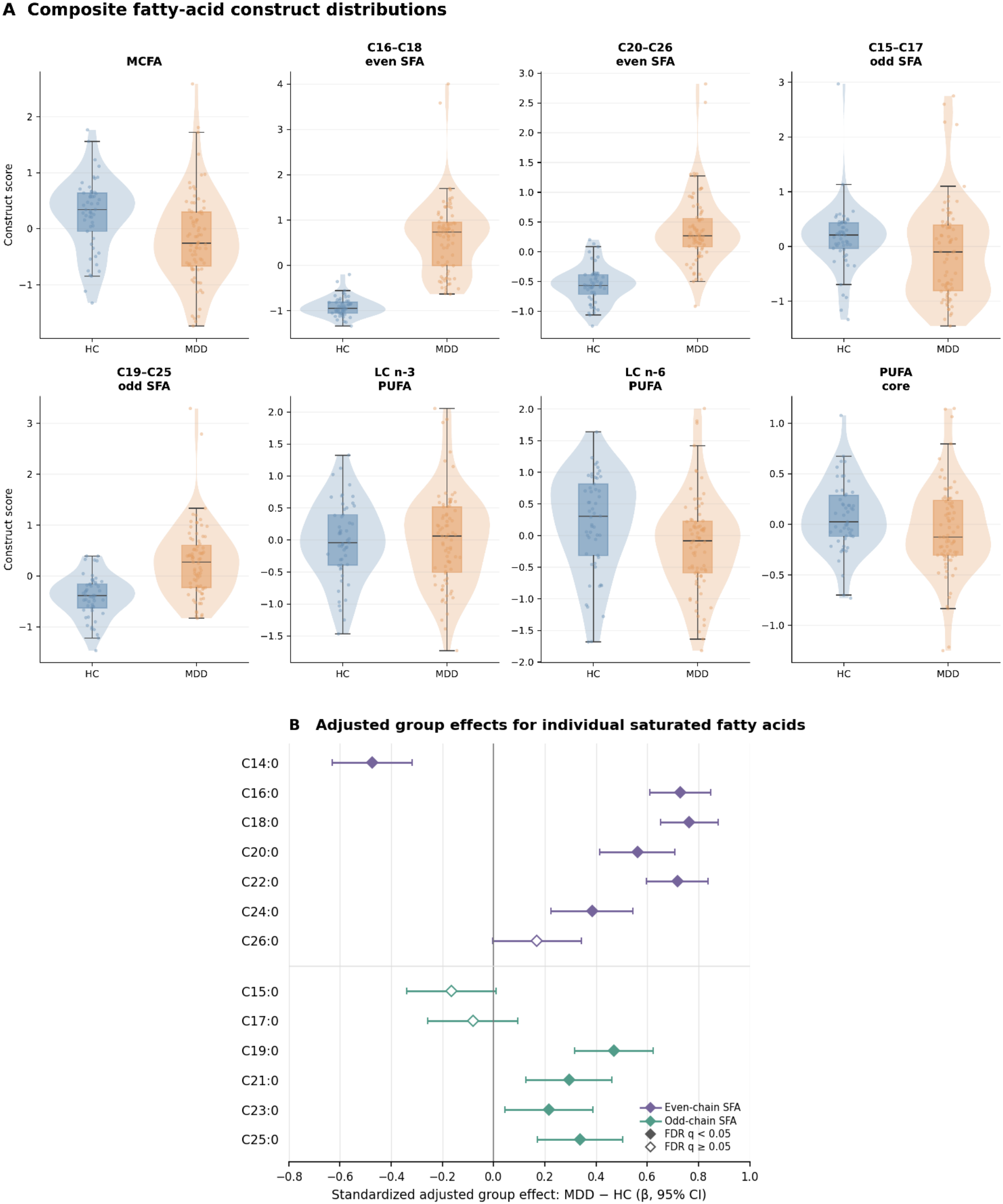
Fatty-acid construct distributions and chain-length-resolved SFA differences. (A) Violin plots with individual observations and box plots for eight composite scores in healthy controls (HC; n = 53) and adolescents with major depressive disorder (MDD; n = 79). (B) Standardized MDD–HC differences (β, 95% CI) from conventional ANCOVA adjusted for age, sex and BMI. Filled symbols indicate Benjamini–Hochberg FDR q < 0.05 across 54 individual FA comparisons. ANCOVA, analysis of covariance; BMI, body mass index; CI, confidence interval; FA, fatty acid; FDR, false discovery rate; LC, long-chain; MCFA, medium-chain fatty acids; PUFA, polyunsaturated fatty acid; SFA, saturated fatty acid.

### 3.4 Fatty-Acid and Psychosocial Associations Across Clinical Domains

Random forest regression models based on FA profiles showed substantial variation in cross-validated performance across the six clinical domains (Table 2). The highest cross-validated coefficients of determination (CV-R²) were obtained for somatic symptoms (0.659), followed by affective symptoms (0.584) and suicidal ideation (0.501). Lower CV-R² values were obtained for resilience (0.352), NSSI (0.317), and self-regulation difficulties (0.203).

**Table 2.** Cross-validated performance of random forest regression models across clinical domains.

| **Clinical domain** | **CV RMSE** | **CV MAE** | **CV R<sup>2</sup>** |
|---|---|---|---|
| Affective symptoms | 0.626 | 0.514 | 0.584 |
| Somatic symptoms | 4.828 | 3.825 | 0.659 |
| Suicidal ideation | 0.687 | 0.582 | 0.501 |
| Non-suicidal self-injury | 0.801 | 0.593 | 0.317 |
| Self-regulation difficulties | 0.864 | 0.710 | 0.203 |
| Resilience | 0.781 | 0.603 | 0.352 |

*Note.* Performance metrics are means from 1,000 repetitions of five-fold cross-validation in the pooled case–control sample. CV, cross-validation; MAE, mean absolute error; RMSE, root mean squared error.

In partial correlation analyses adjusted for age, sex, and BMI, both even-chain SFA composites were positively associated with all five symptom dimensions and negatively with psychological resilience (r = 0.338–0.726 and −0.496 for both composites, respectively). Both composites were also positively associated with childhood trauma, bullying, family dysfunction, and maladaptive parenting (r = 0.175–0.404). C19–C25 odd-chain SFA showed similar associations with all six clinical dimensions, childhood trauma, and family dysfunction. The DHA/EPA ratio was negatively associated with affective distress, somatic symptoms, suicidal ideation, NSSI, self-regulation difficulties, childhood trauma, and family dysfunction, and positively associated with resilience (Figure 3).

**Figure 3.**
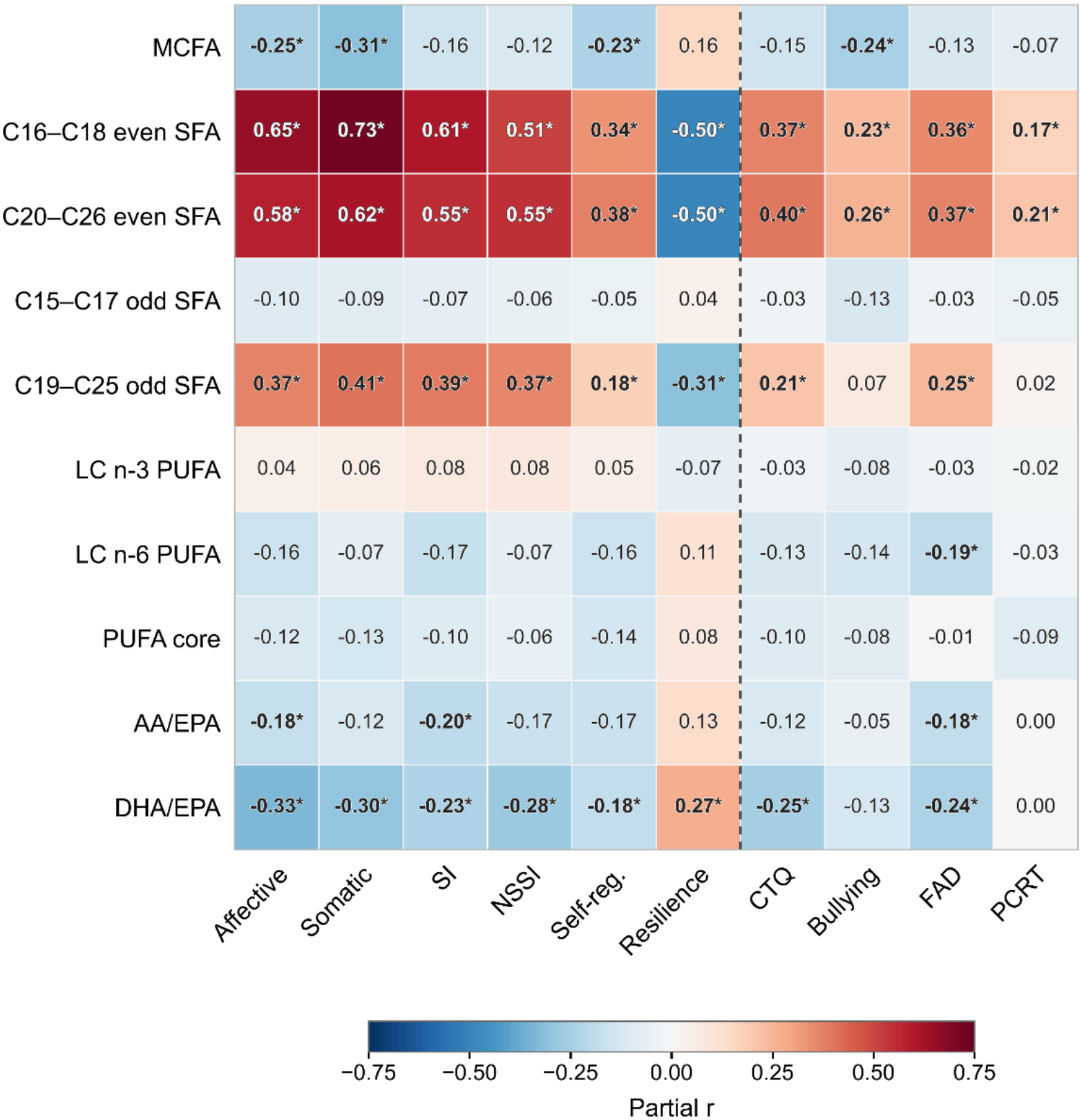
Associations of fatty-acid indicators with clinical and psychosocial dimensions. Colors and values show partial Pearson r adjusted for age, sex and BMI in the pooled HC–MDD sample. The dashed line separates clinical and psychosocial domains; bold values with an asterisk denote nominal two-sided p < 0.05 without multiplicity correction. AA, arachidonic acid; BMI, body mass index; CTQ, Childhood Trauma Questionnaire; DHA, docosahexaenoic acid; EPA, eicosapentaenoic acid; FAD, Family Assessment Device; LC, long-chain; MCFA, medium-chain fatty acids; NSSI, non-suicidal self-injury; PCRT, Parent–Child Relationship Diagnostic Test; PUFA, polyunsaturated fatty acid; SFA, saturated fatty acid; SI, suicidal ideation; self-reg, self-regulation difficulties; HC, healthy control; MDD, major depressive disorder.

Multivariable linear regression models retained different FA constructs across the six clinical domains (Table 3). C16–C18 even-chain SFAs were positively associated with affective symptoms (*β* = 0.474), somatic symptoms (*β* = 0.633), and suicidal ideation (*β* = 0.442), with the largest standardized coefficient observed for somatic symptoms. The AA/EPA ratio was also positively associated with somatic symptoms (*β* = 0.153, *p* = 0.003). C20–C26 even-chain SFAs were positively associated with NSSI spectrum (*β* = 0.499) and negatively associated with resilience (*β* = −0.387), whereas the PUFA core showed negative and positive associations with these respective outcomes (β = −0.248 and 0.246). No FA constructs were retained in the final model for self-regulation difficulties. At least one psychosocial variable was retained in each of the six models. Childhood trauma was positively associated with all five adverse clinical domains and negatively associated with resilience (*β* = −0.199, *p* = 0.021). Bullying victimization was positively associated with affective symptoms, somatic symptoms, suicidal ideation, and self-regulation difficulties. Maladaptive parenting was retained only in the self-regulation model, whereas family dysfunction was retained only in the resilience model. Model R² values ranged from 0.530 to 0.741, and cross-validated R² values ranged from 0.425 to 0.656. The somatic symptoms model had the highest R² (0.741) and CV-R² (0.656), whereas the self-regulation model had the lowest CV-R² (0.425). All overall model F-tests were statistically significant (all *p* < 0.001; Table 3). Additional adjustment for BMI alone or for age, sex, and BMI jointly did not materially alter the magnitude, direction, or statistical significance of the FA coefficients (Supplementary Table S7).

**Table 3.** Multivariable linear regression models and internal cross-validation across six clinical domains.

| **CLINICAL DOMAIN / PREDICTOR** | **B** | **T** | **P** | **VIF** | **R<sup>2</sup>** | **ADJ. R<sup>2</sup>** | **CV-R<sup>2</sup>** | **CV-MAE** | **CV-RMSE** | **F(DF1, DF2)** |
|---|---|---|---|---|---|---|---|---|---|---|
| **Affective symptoms** |  |  | **<0.001** |  | **0.698** | **0.691** | **0.623** | **0.482** | **0.615** | **96.24 (3,125)** |
| C16–C18 even-chain SFA | +0.474 | +8.91 | <0.001 | 1.17 |  |  |  |  |  |  |
| Childhood trauma (CTQ) | +0.370 | +5.95 | <0.001 | 1.60 |  |  |  |  |  |  |
| Bullying | +0.232 | +3.92 | <0.001 | 1.45 |  |  |  |  |  |  |
| **Somatic symptoms** |  |  | **<0.001** |  | **0.741** | **0.732** | **0.656** | **3.843** | **4.988** | **88.57 (4,124)** |
| C16–C18 even-chain SFA | +0.633 | +11.8 | <0.001 | 1.37 |  |  |  |  |  |  |
| ln(AA/EPA) | +0.153 | +3.07 | 0.003 | 1.19 |  |  |  |  |  |  |
| Childhood trauma (CTQ) | +0.314 | +5.43 | <0.001 | 1.60 |  |  |  |  |  |  |
| Bullying | +0.194 | +3.52 | <0.001 | 1.45 |  |  |  |  |  |  |
| **Suicidal ideation** |  |  | **<0.001** |  | **0.621** | **0.612** | **0.544** | **0.556** | **0.670** | **68.42 (3,125)** |
| C16–C18 even-chain SFA | +0.442 | +7.42 | <0.001 | 1.17 |  |  |  |  |  |  |
| Childhood trauma (CTQ) | +0.383 | +5.50 | <0.001 | 1.60 |  |  |  |  |  |  |
| Bullying | +0.183 | +2.76 | 0.007 | 1.45 |  |  |  |  |  |  |
| **NSSI spectrum** |  |  | **<0.001** |  | **0.535** | **0.524** | **0.457** | **0.554** | **0.727** | **47.51 (3,124)** |
| C20–C26 even-chain SFA | +0.499 | +6.29 | <0.001 | 1.68 |  |  |  |  |  |  |
| PUFA core | -0.248 | -3.35 | 0.001 | 1.46 |  |  |  |  |  |  |
| Childhood trauma (CTQ) | +0.397 | +5.54 | <0.001 | 1.36 |  |  |  |  |  |  |
| **Self-regulation difficulties** |  |  | **<0.001** |  | **0.530** | **0.518** | **0.425** | **0.579** | **0.752** | **46.90 (3,125)** |
| Childhood trauma (CTQ) | +0.379 | +4.43 | <0.001 | 1.94 |  |  |  |  |  |  |
| Bullying | +0.234 | +3.12 | 0.002 | 1.49 |  |  |  |  |  |  |
| Maladaptive parenting (PCRT) | +0.248 | +3.11 | 0.002 | 1.69 |  |  |  |  |  |  |
| **Resilience** |  |  | **<0.001** |  | **0.582** | **0.569** | **0.497** | **0.534** | **0.705** | **43.17 (4,124)** |
| C20–C26 even-chain SFA | -0.387 | -5.03 | <0.001 | 1.76 |  |  |  |  |  |  |
| PUFA core | +0.246 | +3.47 | <0.001 | 1.49 |  |  |  |  |  |  |
| Childhood trauma (CTQ) | -0.199 | -2.33 | 0.021 | 2.15 |  |  |  |  |  |  |
| Family dysfunction (FAD) | -0.369 | -4.53 | <0.001 | 1.96 |  |  |  |  |  |  |

*Note.* Final ordinary least squares (OLS) models used best-subset selection (n = 129; NSSI, n = 128). CV metrics are means from five repetitions of five-fold cross-validation, with selection repeated within each training fold. The final self-regulation model retained only psychosocial predictors; FA candidates were eligible during CV. β, standardized coefficient; AA, arachidonic acid; CTQ, Childhood Trauma Questionnaire; CV, cross-validation; EPA, eicosapentaenoic acid; FAD, Family Assessment Device; MAE, mean absolute error; NSSI, non-suicidal self-injury; PCRT, Parent–Child Relationship Diagnostic Test; PUFA, polyunsaturated fatty acid; RMSE, root mean squared error; SFA, saturated fatty acid; VIF, variance inflation factor; df, degrees of freedom.

In supplementary analyses of conventional PUFA markers, the DHA/EPA ratio was negatively associated with affective symptoms, somatic symptoms, suicidal ideation, and NSSI spectrum, and positively associated with resilience. EPA showed associations in the opposite directions across these domains. DHA was negatively associated only with affective symptoms, whereas neither AA nor the AA/EPA ratio was significantly associated with any of the six clinical domains after FDR correction. No conventional PUFA marker was significantly associated with self-regulation difficulties after FDR correction (Supplementary Table S6).

## 4. Discussion

### 4.1 Differential associations of circulating fatty acids with the clinical dimensions of adolescent MDD

The first major finding of this study is that circulating FA profiles were differentially associated with the clinical dimensions characterizing adolescent MDD. C16–C18 even-chain SFAs were positively associated with affective and somatic symptoms and suicidal ideation, whereas C20–C26 even-chain SFAs were positively associated with NSSI and negatively associated with resilience. In contrast, the PUFA core showed associations in the opposite directions with the latter two clinical dimensions. Interestingly, no FA constructs were retained in the explanatory model for self-regulation difficulties. These findings extend our previous observations that the clinical dimensions of adolescent MDD are associated with partially overlapping metabolic and immune abnormalities, including alterations in lipid profiles, C-peptide, and negative acute-phase proteins (Almulla et al., 2026). Our results are also consistent with our recent observations in young individuals with first-episode MDD (Sirivatanapa et al., 2026) and adult inpatients with severe MDD (Zhang et al., 2026), demonstrating that disturbances in lipid metabolism are associated with overall illness severity, suicidal ideation, and somatic symptom burden. Maes et al. (2024) established that in MDD patients without metabolic syndrome, increased atherogenicity and lowered lipophilic antioxidant defenses are associated with quantitative severity scores of overall severity of depression, suicidal behaviors, somatic symptoms, and recurrence of illness. Collectively, these findings underscore the clinical and pathophysiological relevance of lipid metabolic abnormalities across different age groups and stages of MDD, from depression in adolescents, and first-episode MDD in young adults to severe depressive phenotypes in adults.

These metabolic abnormalities encompass lipidomic signatures indicative of increased lipotoxicity, characterized by elevated levels of ceramides and diacylglycerols, accompanied by reduced levels of carnitines, acylcarnitines, and ether lipids, suggesting disturbances in mitochondrial FA metabolism, peroxisomal lipid metabolism, and membrane lipid homeostasis. From a mechanistic perspective, the positive associations of C16–C18 even-chain SFAs with affective and somatic symptoms and suicidal ideation may reflect increased de novo lipogenesis, altered mitochondrial FA oxidation, and increased availability of substrates for the synthesis of potentially lipotoxic lipid species, including ceramides and diacylglycerols. In contrast, the associations of C20–C26 even-chain SFAs with increased self-injurious behaviors and reduced resilience may reflect alterations in FA elongation, peroxisomal β-oxidation, and sphingolipid metabolism, particularly involving the very-long-chain FA constituents of this composite (Kihara, 2012).

The opposite associations of the PUFA core with self-injurious behaviors and psychological resilience may reflect the involvement of PUFA-dependent membrane remodeling, synaptic plasticity, and lipid-mediated immunoregulatory signaling (Bazinet and Layé, 2014) in the biological mechanisms underpinning resilience and vulnerability to self-injurious behavior. Collectively, these findings suggest that disturbances in different components of FA metabolism may contribute differentially to the clinical phenome of adolescent MDD.

Our multivariable models revealed partially overlapping associations of psychosocial stressors and circulating FAs with the clinical dimensions of adolescent MDD, with FA modules explaining additional variance beyond that explained by psychosocial stressors. These findings extend previous observations linking childhood trauma to lipid metabolic abnormalities in young adults with first-episode MDD and in adult inpatients and outpatients with MDD (Maes et al., 2024; Maes et al., 2026; Sirivatanapa et al., 2026; Zhang et al., 2026). Chen et al. (2024) also reported associations between childhood maltreatment and circulating FAs in adolescents with MDD. Exposure to childhood trauma and repeated bullying may influence FA metabolism through neuroendocrine dysregulation, immune-inflammatory activation, and alterations in sleep, dietary habits, and other behavioral processes (Niu et al., 2025), potentially accounting for their partially overlapping associations with the clinical phenome.

### 4.2 Alterations in circulating FA profiles in adolescent MDD versus controls

Secondary analyses of diagnostic group differences revealed distinct alterations in circulating FA profiles according to FA class, carbon-chain length, and molecular structure. Marked heterogeneity was observed within the SFA family. Among even-chain SFAs, C16:0, C18:0, and several longer-chain species were elevated in MDD, whereas C14:0 was reduced. Among odd-chain SFAs, C19–C25 species were elevated in MDD, whereas C15:0 and C17:0 did not differ significantly between groups. Previous findings in adolescents have been inconsistent. Zhou et al. (2019) reported lower plasma C16:0, whereas Osuna et al. (2023) observed higher erythrocyte proportions of C16:0 and C18:0 but lower proportions of C22:0 and C24:0. In adults with recurrent MDD, Assies et al. (2010) reported increased levels of most shorter-chain SFAs and MUFAs but decreased levels of many longer-chain species, while Jansen et al. (2024) identified an enrichment of long-chain SFAs among metabolites decreased in MDD. These discrepancies may partly reflect differences in biological matrices, FA fractions, and analytical methods. Carbon-chain length is biologically relevant given the substrate specificity of FA elongases and the involvement of very-long-chain FAs in sphingolipid metabolism (Ohno et al., 2010). The observed SFA abnormalities also complement our previous lipidomic findings indicative of increased lipotoxicity and disturbances in mitochondrial and peroxisomal lipid metabolism in young individuals with first-episode MDD and adults with recurrent MDD (Sirivatanapa et al., 2026; Zhang et al., 2026). Our findings indicate that aggregate SFA measures may obscure chain-length-dependent abnormalities.

EPA concentrations were increased, DHA concentrations were decreased, and AA remained unchanged, resulting in lower AA/EPA and DHA/EPA ratios. Previous studies generally reported reduced EPA and DHA levels in adult MDD (see Introduction; Liu et al. (2013)). Osuna et al. (2023) observed lower erythrocyte EPA, DHA, and AA proportions in adolescents with MDD, while Zhou et al. (2019) reported reduced plasma EPA and AA. Thus, our DHA findings corroborate previous observations, whereas EPA showed the opposite pattern. These divergent alterations emphasize that n-3 PUFA abnormalities in adolescent MDD cannot be adequately characterized by aggregate measures or a generalized n-3 PUFA deficiency.

The contrasting PUFA profiles observed in adolescent and adult MDD (see Introduction) may reflect differences in the clinical phenome, developmental stage, and underlying metabolic disturbances. Adolescent MDD encompasses a heterogeneous constellation of clinical dimensions, including affective dysregulation, attention-deficit/hyperactivity symptoms, oppositional-defiant behaviors, impulsivity, self-regulation difficulties, and self-injurious behaviors, which may have distinct metabolic correlates. Moreover, adolescence is characterized by extensive neurodevelopmental remodeling and endocrine changes that may influence PUFA metabolism. Increased EPA coupled with reduced DHA may reflect impaired conversion of EPA to DHA through elongation, desaturation, and peroxisomal β-oxidation, potentially aggravated by increased oxidative degradation or altered tissue utilization of DHA (Sprecher, 2000). Conversely, the PUFA abnormalities observed in adults with recurrent MDD may partly reflect the cumulative effects of repeated depressive episodes and progressive NIMETOX-related metabolic disturbances (Maes et al., 2025b). Collectively, these considerations argue against a uniform model of n-3 PUFA deficiency across depressive phenotypes and developmental stages.

### 4.3 Limitations

Several limitations should be considered when interpreting these findings. First, the cross-sectional design precludes definitive conclusions regarding the causal relationships among circulating FAs, psychosocial stressors, and clinical manifestations. Second, medication exposure and other clinical factors may have influenced both FA profiles and the clinical phenome. Nevertheless, our data suggest that ongoing pharmacological treatment was unlikely to be a major determinant of the observed abnormalities, although the potential effects of previous or cumulative long-term medication exposure cannot be excluded. Third, despite the use of nested cross-validation, independent replication in geographically and culturally diverse populations is warranted to establish the generalizability of our findings. Fourth, dietary intake and lifestyle factors, including physical activity, may have influenced circulating FA profiles. However, alterations in appetite, dietary behavior, and physical activity may themselves constitute manifestations or consequences of depression. Consequently, statistical adjustment for these variables may introduce overadjustment bias by removing variance related to the depressive phenome. Finally, circulating FA concentrations do not necessarily reflect brain lipid composition, tissue-specific lipid metabolism, or the activity of specific metabolic pathways. Longitudinal and mechanistic studies are needed to elucidate the temporal and causal relationships between psychosocial stressors, FA metabolic abnormalities, and the clinical dimensions of adolescent MDD.

### 4.4 Conclusion

Adolescent MDD is characterized by marked alterations in circulating FA profiles, with distinct patterns according to FA class, carbon-chain length, and molecular structure. These abnormalities are associated with affective and somatic symptoms, suicidal ideation, NSSI, and resilience. Importantly, FA composites account for additional variance in these clinical dimensions beyond that accounted for by psychosocial stressors. These findings suggest a potential role for lipotoxicity, alterations in PUFA-dependent membrane remodeling, and disturbances in mitochondrial and peroxisomal FA metabolism. The contrasting FA profiles observed in adolescent and adult MDD may reflect differences in developmental stage, clinical heterogeneity, and underlying pathophysiological processes. Collectively, our findings support a dimensional systems-biology approach to investigating NIMETOX-related pathways that may underlie the heterogeneous clinical phenome of adolescent MDD.

## Data Availability

The data supporting the findings of this study are available from the corresponding author upon reasonable request, subject to ethical and privacy restrictions.

## 6. Declarations

## Ethics approval and consent to participate

The study protocol was approved by the Ethics Committee of the University of Electronic Science and Technology of China (approval no. 31682). For participants younger than 18 years, written informed consent was obtained from a parent or legal guardian, together with written informed assent from the adolescent. Participants aged 18 years provided written informed consent independently. The study was conducted in accordance with the Declaration of Helsinki.

## Consent for publication

Not applicable.

## Availability of data and materials

The de-identified datasets generated and/or analysed during the current study are not publicly available because of ethical restrictions and the sensitive nature of adolescent psychiatric data. They may be made available by the corresponding author upon reasonable request and subject to applicable institutional and ethical approvals.

## Authors’ contributions

## Contributors

P.W.: Conceptualization, Methodology, Formal analysis, Data curation, Visualization, Project administration, Writing – original draft, Writing – review & editing. A.A.: Formal analysis, Writing – original draft, Writing – review & editing. Z.X.: Writing – original draft, Writing – review & editing. Y.Y.Z, J.L, T.C, Y.L: Investigation. Y.H: Methodology, Investigation, Supervision, Project administration, Writing – review & editing. Y.Q.Z.: Resources, Supervision, Project administration, Writing – review & editing. M.M.: Conceptualization, Methodology, Supervision, Funding acquisition, Writing – review & editing. All authors contributed to and approved the final manuscript.

## Acknowledgements

The authors thank all participants and their families, as well as the clinical and research staff involved in participant recruitment, clinical assessment, and data collection.

During the preparation of this manuscript, the authors used ChatGPT and Codex (OpenAI) for English-language refinement, organizational suggestions, and assistance with statistical code development. These tools were not used as autonomous decision-making systems and did not independently determine the study design, analytical strategy, or interpretation of the findings. All AI-assisted text, code, and analytical outputs were critically reviewed and verified by the authors, who take full responsibility for the accuracy and integrity of the final manuscript.

## Abbreviations

AA: Arachidonic acid
ADHD: Attention-deficit/hyperactivity disorder
ANCOVA: Analysis of covariance
AUC: Area under the receiver operating characteristic curve
AUROC: Area under the receiver operating characteristic curve
BIC: Bayesian information criterion
BMI: Body mass index
BSSI: Beck Scale for Suicide Ideation
C-SSRS: Columbia–Suicide Severity Rating Scale
CD-RISC: Connor–Davidson Resilience Scale
CDI: Children’s Depression Inventory
CI: Confidence interval
CTQ: Childhood Trauma Questionnaire
CTQ-SF: Childhood Trauma Questionnaire–Short Form
CV: Cross-validation
DALYs: Disability-adjusted life years
DHA: Docosahexaenoic acid
DSM-5: Diagnostic and Statistical Manual of Mental Disorders, Fifth Edition
EPA: Eicosapentaenoic acid
FAs: Fatty acids
FAD: Family Assessment Device
FDR: False discovery rate
GLA: Gamma-linolenic acid
GLM: General linear model
HAMA-14: 14-item Hamilton Anxiety Rating Scale
HAMD-24: 24-item Hamilton Depression Rating Scale
HC/HCs: Healthy control(s)
HC3: Heteroskedasticity-consistent covariance estimator, type 3
LC: Long-chain
MAE: Mean absolute error
MANCOVA: Multivariate analysis of covariance
MCFA: Medium-chain fatty acids
MDD: Major depressive disorder
MTBE: Methyl tert-butyl ether
MUFA: Monounsaturated fatty acid
NIMETOX: Neuroimmune–metabolic–oxidative stress
NSSI: Non-suicidal self-injury
OLS: Ordinary least squares
OSI: Ottawa Self-Injury Inventory
PC: Principal component
PCA: Principal component analysis
PCRT: Parent–Child Relationship Diagnostic Test
PHQ-15: Patient Health Questionnaire-15
PLS-DA: Partial least squares discriminant analysis
PUFA: Polyunsaturated fatty acid
QC-RSD: Quality-control relative standard deviation
RMSE: Root mean squared error
SCARED: Screen for Child Anxiety Related Emotional Disorders
SD: Standard deviation
SFA: Saturated fatty acid
SI: Suicidal ideation
SNAP-IV: Swanson, Nolan, and Pelham Rating Scale-IV
SSRI: Selective serotonin reuptake inhibitor
UPLC–MS/MS: Ultra-performance liquid chromatography–tandem mass spectrometry
VIF: Variance inflation factor

