## Supplementary Material for "Saturated and Polyunsaturated Fatty-Acid Dysregulation in Adolescent Major Depressive Disorder: A Systems-Biology Investigation"


Table S1. Definitions and scoring of the six clinical outcome dimensions

Table S2. Composition of derived psychosocial domains

Table S3. Adjusted group differences in individual fatty acids

Table S4. Composition of fatty-acid constructs used in the analyses

Table S5. Group differences in fatty-acid constructs between adolescents with MDD and healthy controls

Table S6. Associations of conventional PUFA markers with clinical dimensions

Table S7. Sensitivity analysis of fatty-acid associations after additional covariate adjustment

### Fatty-Acid Measurement and Analytical Quality Control

Serum free fatty acids were measured by targeted ultra-performance liquid chromatography–tandem mass spectrometry (UPLC–MS/MS) at Guangzhou Verygenome Technology Co., Ltd. (Guangzhou, China). Fatty acids were extracted from serum using a methanol/methyl tert-butyl ether-based procedure. Chromatographic separation was performed using an ACQUITY UPLC system with a C18 column, and mass-spectrometric detection was performed on an AB SCIEX Triple Quad 6500+ instrument using electrospray ionization in negative-ion mode and multiple-reaction monitoring. Chromatographic peaks were processed using MultiQuant software, and quantitative concentrations were reported in $\mu$g/mL.

Pooled quality-control samples generated from study samples were included during the analytical procedure to assess measurement reproducibility. Fatty acids with a QC relative standard deviation $\geq 30\%$ were excluded from downstream analyses. Species for which the analytical procedure did not provide sufficient structural resolution to distinguish potentially overlapping isomeric forms were also excluded. After application of these analytical eligibility criteria, 54 individual fatty acids were retained for statistical analysis.

Table S1: Definitions and scoring of the six clinical outcome dimensions

| Outcome dimension | Definition / indicators | Score used in the present analyses |
| --- | --- | --- |
| Affective distress | Children’s Depression Inventory (CDI) and Screen for Child Anxiety Related Emotional Disorders (SCARED) | First-component PCA score |
| Somatic symptoms | Patient Health Questionnaire-15 (PHQ-15) | PHQ-15 total score |
| Suicidal ideation | Beck Scale for Suicide Ideation last-week score (Beck-LW), lifetime score (Beck-AL), and C-SSRS suicidal-ideation severity | First-component PCA score |
| NSSI spectrum | NSSI frequency, number of methods, and number of body locations assessed using the Ottawa Self-Injury Inventory | First-component PCA score |
| Self-regulation difficulties | SNAP-IV attention-deficit, hyperactivity/impulsivity, and oppositional-defiant dimensions | First-component PCA score |
| Resilience | CD-RISC Tenacity, Strength, and Optimism dimensions | First-component PCA score |

*Note.* C-SSRS = Columbia–Suicide Severity Rating Scale; CD-RISC = Connor–Davidson Resilience Scale; NSSI = non-suicidal self-injury; PCA = principal component analysis; SNAP-IV = Swanson, Nolan, and Pelham Rating Scale-IV.

Table S2: Composition of derived psychosocial domains

| Domain | Indicators |
| --- | --- |
| *Psychosocial domains* | |
| Family dysfunction | PS, CM, RL, AR, AI, BC, GF |
| Maladaptive parenting | Rejection, Control, Protection, Inconsistency |
| Childhood trauma | PN, EN, EA, PA |
| Bullying | Verbal, physical, relational bullying |
| *Clinical domains* | |
| Resilience | Tenacity, Strength, Optimism |
| Affective distress | CDI, SCARED |
| Suicidal ideation | Beck-LW, Beck-AL, SI severity |
| Self-regulation difficulties | SNAP-AD, SNAP-HI, SNAP-ODD |
| NSSI spectrum | Frequency, methods, locations |

*Note.* All listed domain scores are first-component scores. PS, problem solving; CM, communication; RL, roles; AR, affective responsiveness; AI, affective involvement; BC, behavior control; GF, general functioning; PN, physical neglect; EN, emotional neglect; EA, emotional abuse; PA, physical abuse; CDI, Children’s Depression Inventory; SCARED, Screen for Child Anxiety Related Emotional Disorders; Beck-LW, last-week score; Beck-AL, lifetime score; SI, suicidal ideation; SNAP-AD, attention deficit; SNAP-HI, hyperactivity/impulsivity; SNAP-ODD, oppositional-defiant symptoms; NSSI, non-suicidal self-injury.

Table S3: Adjusted group differences in individual fatty acids

| Original ID | Fatty acid name | Liebisch annotation | Omega | Adjusted $\beta$ (95% CI) | FDR $q$ |
|---|---|---|---|---|---|
| C11:0 | Undecanoic acid | FA 11:0 | — | -0.229 [-0.401, -0.058] | **0.019** |
| C12:0 | Lauric acid | FA 12:0 | — | -0.200 [-0.372, -0.028] | **0.041** |
| C14:0 | Myristic acid | FA 14:0 | — | -0.474 [-0.631, -0.318] | <**0.001** |
| C14:1T | Myristelaidic acid | FA 14:1(9E) | $n$-5 | -0.211 [-0.384, -0.038] | **0.032** |
| C15:0 | Pentadecanoic acid | FA 15:0 | — | -0.165 [-0.339, 0.010] | 0.099 |
| C15:1 | cis-10-Pentadecenoic acid | FA 15:1(10Z) | $n$-5 | 0.177 [0.005, 0.350] | 0.073 |
| C15:1T | trans-10-Pentadecenoic acid | FA 15:1(10E) | $n$-5 | 0.038 [-0.136, 0.213] | 0.718 |
| C16:0 | Palmitic acid | FA 16:0 | — | 0.729 [0.609, 0.848] | <**0.001** |
| C16:1T | Palmitelaidic acid | FA 16:1(9E) | $n$-7 | -0.297 [-0.466, -0.128] | **0.002** |
| C16:3 | Hexadecatrienoic acid | FA 16:3(6Z,9Z,12Z) | $n$-4 | -0.189 [-0.363, -0.016] | 0.057 |
| C16:4 | Hexadecatetraenoic acid | FA 16:4(4Z,8Z,10Z,14Z) | $n$-2 | 0.155 [-0.019, 0.329] | 0.113 |
| C16:5 | Hexadecapentaenoic acid | FA 16:5(4Z,7Z,9Z,11Z,13Z) | $n$-3 | -0.250 [-0.418, -0.082] | **0.008** |
| C17:0 | Heptadecanoic acid | FA 17:0 | — | -0.081 [-0.257, 0.095] | 0.448 |
| C17:1 | cis-10-Heptadecenoic acid | FA 17:1(10Z) | $n$-7 | 0.158 [-0.013, 0.330] | 0.103 |
| C17:1T | trans-10-Heptadecenoic acid | FA 17:1(10E) | $n$-7 | -0.355 [-0.521, -0.189] | <**0.001** |
| C17:3 | Heptadecatrienoic acid | FA 17:3(3Z,6Z,9Z) | $n$-8 | -0.151 [-0.324, 0.023] | 0.123 |
| C18:0 | Stearic acid | FA 18:0 | — | 0.764 [0.652, 0.877] | <**0.001** |
| C18:1N7 | cis-Vaccenic acid | FA 18:1(11Z) | $n$-7 | 0.427 [0.267, 0.586] | <**0.001** |
| C18:2N6 | Linoleic acid | FA 18:2(9Z,12Z) | $n$-6 | 0.120 [-0.054, 0.293] | 0.236 |
| C18:2N6T | Linoelaidic acid | FA 18:2(9E,12E) | $n$-6 | -0.094 [-0.269, 0.080] | 0.369 |
| C18:5 | Octadecapentaenoic acid | FA 18:5 | ND | -0.780 [-0.886, -0.674] | <**0.001** |
| C19:0 | Nonadecanoic acid | FA 19:0 | — | 0.470 [0.316, 0.624] | <**0.001** |
| C19:1N12T | trans-7-Nonadecenoic acid | FA 19:1(7E) | $n$-12 | 0.421 [0.266, 0.576] | <**0.001** |
| C19:1N9T | trans-10-Nonadecenoic acid | FA 19:1(10E) | $n$-9 | -0.054 [-0.230, 0.123] | 0.604 |
| C19:2 | Nonadecadienoic acid | FA 19:2(10Z,13Z) | $n$-6 | 0.012 [-0.164, 0.188] | 0.924 |
| C19:3 | 8,11,14-Nonadecatrienoic acid | FA 19:3(8Z,11Z,14Z) | $n$-5 | 0.259 [0.088, 0.430] | **0.007** |

Continued on next page

Table S3 – continued

| Original ID | Fatty acid name | Liebisch annotation | Omega | Adjusted $\beta$ (95% CI) | FDR $q$ |
| --- | --- | --- | --- | --- | --- |
| C19:4 | Nonadecatetraenoic acid | FA 19:4 | *n*-10 | -0.033 [-0.209, 0.142] | 0.751 |
| C20:0 | Arachidic acid | FA 20:0 | — | 0.562 [0.415, 0.708] | <**0.001** |
| C20:1 | cis-11-Eicosenoic acid | FA 20:1(11Z) | *n*-9 | -0.100 [-0.275, 0.076] | 0.346 |
| C20:1T | trans-11-Eicosenoic acid | FA 20:1(11E) | *n*-9 | 0.535 [0.391, 0.680] | <**0.001** |
| C20:2 | Eicosadienoic acid | FA 20:2(11Z,14Z) | *n*-6 | -0.211 [-0.380, -0.043] | **0.028** |
| C20:3N3 | *n*-3 Eicosatrienoic acid | FA 20:3(11Z,14Z,17Z) | *n*-3 | 0.006 [-0.170, 0.182] | 0.948 |
| C20:3N6 | Dihomo-$\gamma$-linolenic acid | FA 20:3(8Z,11Z,14Z) | *n*-6 | 0.068 [-0.108, 0.244] | 0.522 |
| C20:4N6 | Arachidonic acid | FA 20:4(5Z,8Z,11Z,14Z) | *n*-6 | -0.084 [-0.255, 0.088] | 0.422 |
| C20:5N3 | Eicosapentaenoic acid | FA 20:5(5Z,8Z,11Z,14Z,17Z) | *n*-3 | 0.305 [0.138, 0.473] | **0.001** |
| C20:6 | Eicosahexaenoic acid | FA 20:6(5Z,8Z,10Z,12Z,14Z,17Z) | *n*-3 | -0.341 [-0.506, -0.176] | <**0.001** |
| C21:0 | Heneicosanoic acid | FA 21:0 | — | 0.294 [0.126, 0.462] | **0.002** |
| C21:1 | cis-10-Heneicosenoic acid | FA 21:1(10Z) | *n*-11 | 0.010 [-0.165, 0.185] | 0.925 |
| C21:3 | Heneicosatrienoic acid | FA 21:3(5Z,14Z,17Z) | *n*-4 | 0.078 [-0.097, 0.254] | 0.454 |
| C22:0 | Behenic acid | FA 22:0 | — | 0.717 [0.597, 0.836] | <**0.001** |
| C22:1N9 | Erucic acid | FA 22:1(13Z) | *n*-9 | -0.060 [-0.234, 0.114] | 0.561 |
| C22:1N9T | Brassidic acid | FA 22:1(13E) | *n*-9 | -0.377 [-0.539, -0.215] | <**0.001** |
| C22:2 | Docosadienoic acid | FA 22:2(13Z,16Z) | *n*-6 | 0.160 [-0.014, 0.334] | 0.103 |
| C22:3 | Docosatrienoic acid | FA 22:3(3Z,6Z,9Z) | *n*-13 | 0.178 [0.004, 0.352] | 0.073 |
| C22:4N6 | Adrenic acid | FA 22:4(7Z,10Z,13Z,16Z) | *n*-6 | -0.273 [-0.441, -0.105] | **0.004** |
| C22:5N6 | *n*-6 Docosapentaenoic acid | FA 22:5(4Z,7Z,10Z,13Z,16Z) | *n*-6 | -0.343 [-0.505, -0.181] | <**0.001** |
| C22:6N3 | Docosahexaenoic acid | FA 22:6(4Z,7Z,10Z,13Z,16Z,19Z) | *n*-3 | -0.273 [-0.444, -0.103] | **0.004** |
| C22:7 | Docosaheptaenoic acid | FA 22:7(4Z,7Z,9Z,11Z,13Z,16Z,19Z) | *n*-3 | 0.274 [0.105, 0.443] | **0.004** |
| C23:0 | Tricosanoic acid | FA 23:0 | — | 0.216 [0.044, 0.388] | **0.028** |
| C24:0 | Lignoceric acid | FA 24:0 | — | 0.384 [0.224, 0.545] | <**0.001** |
| C24:1 | Nervonic acid | FA 24:1(15Z) | *n*-9 | 0.430 [0.271, 0.590] | <**0.001** |

Continued on next page

Table S3 – continued

| Original ID | Fatty acid name | Liebisch annotation | Omega | Adjusted $\beta$ (95% CI) | FDR $q$ |
|---|---|---|---|---|---|
| C25:0 | Pentacosanoic acid | FA 25:0 | — | 0.338 [0.172, 0.504] | <**0.001** |
| C26:0 | Cerotic acid | FA 26:0 | — | 0.169 [-0.004, 0.343] | 0.089 |
| C26:1 | cis-10-Hexacosenoic acid | FA 26:1(10Z) | $n$-16 | 0.064 [-0.112, 0.240] | 0.544 |

*Note.* FA names and structural shorthand follow laboratory annotations and Liebisch et al. (2020). Z and E indicate cis and trans configurations; ND, not determined; —, not applicable. Standardized $\beta$ (95% CI) denotes the MDD–HC difference from conventional ANCOVA adjusted for age, sex and BMI; positive values indicate higher concentrations in MDD. Bold $q$ values indicate Benjamini–Hochberg FDR $q < 0.05$ across 54 tests. ANCOVA, analysis of covariance; BMI, body mass index; CI, confidence interval; FA, fatty acid; FDR, false discovery rate; HC, healthy control; MDD, major depressive disorder.

Table S4: Composition of fatty-acid constructs used in the analyses

| Construct | Definition / included fatty acids |
|---|---|
| Medium-chain fatty acids (MCFA) | C11:0, C12:0 |
| C16–C18 even-chain SFAs | C16:0, C18:0 |
| C20–C26 even-chain SFAs | C20:0, C22:0, C24:0, C26:0 |
| C15–C17 odd-chain SFAs | C15:0, C17:0 |
| C19–C25 odd-chain SFAs | C19:0, C21:0, C23:0, C25:0 |
| LC n-3 PUFA | C20:3N3, C20:5N3, C22:6N3 |
| LC n-6 PUFA | C20:3N6, C20:4N6, C22:4N6, C22:5N6 |
| PUFA core | C16:3N4, C16:4N2, C16:5N3, C17:3N8, C18:5, C19:2N6, C19:3N5, C19:4N10, C20:2N6, C20:6N3, C21:3N3, C22:2N6, C22:3N13, C22:7N3 |
| AA/EPA | C20:4N6 to C20:5N3 |
| DHA/EPA | C22:6N3 to C20:5N3 |

*Note.* Composite scores are equal-weight means of log-transformed, standardized FA concentrations. Ratios are log differences: $\ln(\mathrm{AA}) - \ln(\mathrm{EPA})$ and $\ln(\mathrm{DHA}) - \ln(\mathrm{EPA})$. AA, arachidonic acid; DHA, docosahexaenoic acid; EPA, eicosapentaenoic acid; FA, fatty acid; LC, long-chain; PUFA, polyunsaturated fatty acid; SFA, saturated fatty acid.


Liebisch G, Fahy E, Aoki J, et al. Update on LIPID MAPS classification, nomenclature, and shorthand notation for MS-derived lipid structures. *J Lipid Res*. 2020;61(12):1539–1555. doi: 10.1194/jlr.S120001025.

Table S5: Group differences in fatty-acid constructs between adolescents with MDD and healthy controls

| FA construct | HC, mean ± SD | MDD, mean ± SD | $F(1, 127)$ | $p$ | FDR $q$ |
|---|---|---|---|---|---|
| *Composite constructs* | | | | | |
| MCFA | 0.258 ± 0.645 | −0.173 ± 0.798 | 10.775 | 0.001 | **0.003** |
| C16–C18 even-chain SFA | −0.914 ± 0.213 | 0.613 ± 0.817 | 169.776 | < 0.001 | < 0.001 |
| C20–C26 even-chain SFA | −0.552 ± 0.310 | 0.370 ± 0.583 | 111.381 | < 0.001 | < 0.001 |
| C15–C17 odd-chain SFA | 0.154 ± 0.605 | −0.103 ± 0.890 | 3.056 | 0.083 | 0.104 |
| C19–C25 odd-chain SFA | −0.406 ± 0.418 | 0.272 ± 0.710 | 37.957 | < 0.001 | < 0.001 |
| LC n-3 PUFA | −0.021 ± 0.616 | 0.014 ± 0.734 | 0.042 | 0.838 | 0.838 |
| LC n-6 PUFA | 0.194 ± 0.780 | −0.130 ± 0.760 | 5.499 | 0.021 | **0.029** |
| PUFA core | 0.074 ± 0.342 | −0.050 ± 0.446 | 2.790 | 0.097 | 0.108 |
| *Ratio indicators* | | | | | |
| AA/EPA | 0.346 ± 0.357 | 0.140 ± 0.413 | 8.139 | 0.005 | **0.008** |
| DHA/EPA | −0.616 ± 0.413 | −0.961 ± 0.407 | 23.394 | < 0.001 | < 0.001 |

*Note.* Group means and SDs are unadjusted. $F(1, 127)$ tests diagnosis in ANCOVA adjusted for age, sex and BMI ($n = 132$). Bold $q$ values indicate Benjamini–Hochberg FDR $q < 0.05$ across 10 tests. AA, arachidonic acid; ANCOVA, analysis of covariance; BMI, body mass index; DHA, docosahexaenoic acid; EPA, eicosapentaenoic acid; FA, fatty acid; FDR, false discovery rate; HC, healthy control; LC, long-chain; MCFA, medium-chain fatty acids; MDD, major depressive disorder; PUFA, polyunsaturated fatty acid; SD, standard deviation; SFA, saturated fatty acid.

Table S6: Associations of conventional PUFA markers with clinical dimensions

| **Panel A. PUFA ratios** | | | | |
|---|---|---|---|---|
| Outcome | Predictor | Standardized $\beta$ (95% CI) | $p$ | FDR $q$ |
| Affective distress | AA/EPA | −0.180 [−0.353, −0.008] | 0.041 | 0.076 |
| | DHA/EPA | −0.332 [−0.496, −0.168] | $< 0.001$ | **0.003** |
| Somatic symptoms | AA/EPA | −0.118 [−0.291, 0.055] | 0.179 | 0.224 |
| | DHA/EPA | −0.294 [−0.459, −0.129] | $< 0.001$ | **0.009** |
| Suicidal ideation | AA/EPA | −0.196 [−0.366, −0.025] | 0.025 | 0.058 |
| | DHA/EPA | −0.229 [−0.397, −0.061] | 0.008 | **0.027** |
| NSSI spectrum | AA/EPA | −0.163 [−0.336, 0.009] | 0.063 | 0.099 |
| | DHA/EPA | −0.271 [−0.437, −0.104] | 0.002 | **0.015** |
| Self-regulation difficulties | AA/EPA | −0.167 [−0.337, 0.004] | 0.055 | 0.097 |
| | DHA/EPA | −0.178 [−0.347, −0.009] | 0.039 | 0.076 |
| Resilience | AA/EPA | 0.132 [−0.039, 0.302] | 0.130 | 0.177 |
| | DHA/EPA | 0.263 [0.098, 0.428] | 0.002 | **0.015** |
| **Panel B. Individual fatty acids** | | | | |
| Outcome | Predictor | Standardized $\beta$ (95% CI) | $p$ | FDR $q$ |
| Affective distress | EPA | 0.231 [0.061, 0.401] | 0.008 | **0.027** |
| | DHA | −0.243 [−0.411, −0.075] | 0.005 | **0.025** |
| | AA | −0.059 [−0.237, 0.120] | 0.516 | 0.574 |
| Somatic symptoms | EPA | 0.231 [0.063, 0.400] | 0.008 | **0.027** |
| | DHA | −0.200 [−0.369, −0.031] | 0.021 | 0.052 |
| | AA | 0.014 [−0.163, 0.191] | 0.877 | 0.877 |
| Suicidal ideation | EPA | 0.216 [0.046, 0.385] | 0.013 | **0.040** |
| | DHA | −0.137 [−0.308, 0.034] | 0.116 | 0.165 |
| | AA | −0.088 [−0.264, 0.089] | 0.326 | 0.376 |
| NSSI spectrum | EPA | 0.250 [0.081, 0.418] | 0.004 | **0.024** |
| | DHA | −0.165 [−0.335, 0.006] | 0.058 | 0.097 |
| | AA | −0.027 [−0.204, 0.150] | 0.763 | 0.818 |
| Self-regulation difficulties | EPA | 0.113 [−0.058, 0.284] | 0.194 | 0.233 |
| | DHA | −0.136 [−0.306, 0.033] | 0.114 | 0.165 |
| | AA | −0.120 [−0.295, 0.055] | 0.177 | 0.224 |
| Resilience | EPA | −0.205 [−0.373, −0.037] | 0.017 | **0.047** |
| | DHA | 0.180 [0.012, 0.348] | 0.035 | 0.076 |
| | AA | 0.019 [−0.156, 0.194] | 0.831 | 0.859 |

*Note.* Separate regressions of log concentrations or log-ratios adjusted for age, sex and body mass index. Bold $q$ indicates Benjamini–Hochberg FDR $q < 0.05$ across 30 tests; CIs are nominal. AA, arachidonic acid; CI, confidence interval; DHA, docosahexaenoic acid; EPA, eicosapentaenoic acid; FDR, false discovery rate; NSSI, non-suicidal self-injury; PUFA, polyunsaturated fatty acid.

Table S7: Sensitivity analysis of fatty-acid associations with clinical dimensions after additional covariate adjustment

| | | Standardized $\beta$ (95% CI) | | |
|---|---|---|---|---|
| Clinical dimension | FA predictor | Model A<br>Original | Model B<br>+ BMI | Model C<br>+ Age, sex, BMI |
| Affective distress | C16–C18 even-chain SFA | 0.474 [0.369, 0.579] | 0.474 [0.369, 0.580] | 0.465 [0.357, 0.572] |
| Somatic symptoms | C16–C18 even-chain SFA | 0.633 [0.527, 0.738] | 0.632 [0.525, 0.738] | 0.617 [0.510, 0.724] |
| | $AA/EPA$ | 0.153 [0.054, 0.252] | 0.151 [0.052, 0.251] | 0.155 [0.056, 0.254] |
| Suicidal ideation | C16–C18 even-chain SFA | 0.442 [0.324, 0.560] | 0.442 [0.324, 0.561] | 0.422 [0.303, 0.542] |
| NSSI spectrum | C20–C26 even-chain SFA | 0.499 [0.342, 0.656] | 0.494 [0.337, 0.652] | 0.501 [0.342, 0.660] |
| | PUFA core | −0.248 [−0.394, −0.101] | −0.245 [−0.391, −0.098] | −0.235 [−0.381, −0.089] |
| Resilience | C20–C26 even-chain SFA | −0.387 [−0.540, −0.235] | −0.392 [−0.543, −0.240] | −0.388 [−0.540, −0.236] |
| | PUFA core | 0.246 [0.106, 0.386] | 0.257 [0.118, 0.397] | 0.243 [0.104, 0.382] |

*Note.* Model A is the original Table 3 model; B adds BMI; C adds age, sex and BMI. All original predictors and the outcome-specific sample were held fixed. Standardized $\beta$ (95% CI) uses conventional OLS standard errors. Self-regulation is omitted because its final model retained no FA predictor. AA, arachidonic acid; BMI, body mass index; CI, confidence interval; EPA, eicosapentaenoic acid; FA, fatty acid; NSSI, non-suicidal self-injury; OLS, ordinary least squares; PUFA, polyunsaturated fatty acid; SFA, saturated fatty acid.
